# What occupations do registered nurses hold? A cross-sectional study of linked register and census data in England and Wales

**DOI:** 10.64898/2026.12.08.26369966

**Authors:** Michelle Jamieson, Iain Atherton

## Abstract

**Background:** Knowing how many nurses are registered to practise provides only part of the information required to understand the supply of nurses.

**Objectives:** To examine the extent to which registered nurses work as nurses, the characteristics associated with nursing employment and the other occupations registered nurses hold.

**Design:** Cross-sectional study using linked professional registration and census data. Participants: 526,295 linked nursing registrants aged 21 years or older in England and Wales in 2021.

**Methods:** We examined employment status, main occupation and usual weekly working hours. Unadjusted and multivariable logistic regression models were used to examine differences in occupational employment, with adjusted average marginal effects calculated to aid interpretation.

**Results:** Most registered nurses were in employment (95.7%), of whom 88.5% held a main occupation classified as nursing. Working 16-30 hours per week was more common among those employed in nursing occupations. Following adjustment, differences in occupational employment according to registration history remained pronounced, whilst associations with age changed considerably. Differences were also apparent according to field of registration and country of initial training, with generally smaller associations for health and household circumstances. Management, higher education teaching and other health professions were common among those employed outside nursing occupations, whilst 4,150 worked in care-support occupations.

**Conclusions:** Employment outside nursing occupations should not necessarily be interpreted as a loss of nursing expertise or as a source of additional nursing workforce capacity. In considering how the supply of nurses might be increased, greater attention should be given to the work registered nurses already undertake.

**What is already known:** • The number of nurses registered to practise does not necessarily correspond to the number working in nursing occupations.

• Nurses may pursue other occupations because of difficulties experienced in nursing employment or opportunities available elsewhere.

• Registered nurses working in other occupations do not necessarily constitute a workforce reserve that can readily be drawn upon to increase nursing provision.

**What this paper adds:** • Among employed nursing registrants in England and Wales in 2021, 88.5% held a main occupation classified as nursing.

• The relationship between professional registration and nursing employment differed considerably according to registration history, field of nursing registration and country of initial training.

• Whilst management, education and other health professions were common occupations among registered nurses employed outside nursing, over 4,000 worked in care-support occupations for which nursing registration is not ordinarily required.

## 1. Introduction

Not everyone who is registered to practise will work as a nurse. A nursing degree opens many possibilities given the skills and abilities required. Programmes require graduates to demonstrate both theoretical knowledge and practical ability, including first-hand experience of working with patients and the public (Nursing and Midwifery Council [NMC], 2023). It is hardly surprising, then, that nurses may find work beyond the immediate roles for which their course has prepared them. Research in Australia found that nurses who had pursued other careers considered their nursing experience valuable in securing subsequent employment, with many taking up management positions, including outside healthcare (Duffield and Franks, 2002; Duffield et al., 2004a). However, what constitutes a successful career for an individual nurse may not necessarily coincide with the needs of those planning the nursing workforce.

Given the evidence linking registered nurse staffing to patient outcomes (Dall’Ora et al., 2022), there is considerable interest in how the supply of nurses might be increased. The United Kingdom, like many countries, has placed considerable reliance on international recruitment. Internationally educated professionals accounted for nearly half of those joining the Nursing and Midwifery Council register in 2023-24, and just over one-quarter in 2025-26 (NMC, 2026). However, the vagaries of international supply make such strategies risky. The domestic supply should not be overlooked.

Alongside efforts to increase the number of nurses educated domestically, there is reason to consider the extent to which the skills of those already registered might be drawn upon.

Knowing how many people are qualified to practise provides only part of the information needed to plan the workforce (Antonazzo et al., 2003; Shields, 2004). Some will not be in employment, others will work in occupations other than nursing, and those working as nurses will vary in the number of hours they work. Hanel et al. (2014) found that nursing labour supply may be more responsive to pay than previously estimated when employment in other occupations is considered. Increasing the number of people trained as nurses is, therefore, only one of several means by which the nursing workforce might be increased.

Another possibility would be to encourage those already registered to take up nursing posts. However, not all those who are registered will necessarily be available to take up such posts. In the United States, Nooney et al. (2010) found that different characteristics were associated with changing occupation and withdrawing from employment altogether. Using Canadian registration records, Alameddine et al. (2011) similarly found considerable variation in the likelihood of returning to nursing, with those actively seeking nursing employment most likely to return. More recently, Hjemås and Syse (2023) found that many nurses working outside Norwegian health services were employed in education and public administration. The authors questioned whether there was a substantial reserve of nurses who could be drawn upon to increase the provision of care. Knowing how many registered nurses are not working as nurses provides, therefore, only a starting point for considering how the workforce might be increased.

Research examining why nurses work elsewhere has highlighted both dissatisfaction with nursing employment and the opportunities available in other occupations (Black et al., 2008; Kroczek, 2024). Similar questions have arisen in research on other professions. In the United States, Brummet et al. (2025) found that most teachers leaving the school district they studied continued to work within education. Furthermore, the qualifications formally required for an occupation do not necessarily tell us whether individuals draw upon their previous professional education in their work (Feather et al., 2026). Consider, for example, a registered nurse employed in educating future nurses and another working as a healthcare assistant. Both may be identified as working in occupations other than nursing, yet their employment raises quite different questions. Recruiting the former into a nursing post could have consequences for the education of future nurses, whilst the employment of the latter raises questions about the circumstances in which someone eligible to practise as a nurse undertakes work that does not ordinarily require nursing registration.

The work undertaken by nurses also needs to be considered in relation to their professional backgrounds and personal circumstances. In the United Kingdom, Barron and West (2005) identified associations between nurses’ age, sex, qualifications and country of birth and the duration of nursing employment. In the United States, Black et al. (2010) found that men were more likely to work outside nursing and that, among married nurses, having young children and a longer period since graduation were also associated with working outside nursing. Personal circumstances may, however, have different implications for different aspects of employment. Pora (2025), for example, found that motherhood was more closely related to working part-time in French hospital nursing than to leaving hospital nursing posts. Research with nursing staff across Europe has also identified associations between work ability and subsequent changes in employment (Rongen et al., 2014). These characteristics are unlikely to be independent of one another. Nurses at different stages of their careers may also differ in their health and responsibilities outside work. Examining characteristics in isolation may therefore provide a limited understanding of differences in nursing employment.

There is also reason to consider whether opportunities for career development are equally available to nurses. Research in the United Kingdom has identified differences in career progression according to sex, ethnicity and country of training (Punshon et al., 2019; Johnson et al., 2021; Pressley et al., 2023). Whilst these studies principally concern progression within nursing, differences in professional opportunities may also extend to employment outside the profession. A high proportion of a particular group working as nurses might be viewed positively by those planning the workforce but would not necessarily indicate that those nurses had equal opportunities to pursue other kinds of professional work. Understanding differences in the occupations held by registered nurses is consequently of interest for reasons other than determining where additional nurses might be recruited.

In the United Kingdom, the NMC regulates nurses and maintains a register of those eligible to practise. Nurses can be registered in one or more of four fields: adult, children’s, mental health and learning disability nursing, reflecting differences in the populations with whom they are educated to work (NMC, 2018). The fields in which someone is registered do not, however, necessarily tell us the nature of the work they currently undertake. Earlier research following newly qualified nurses in England identified differences between adult, children’s and mental health nurses in their experiences of employment and, in some analyses, the likelihood of continuing to work as nurses (Murrells et al., 2008a, 2008b). More recent research has documented changes in the settings in which mental health nurses work (Brimblecombe, 2023). If the relationship between registration and nursing employment differs between fields, similar numbers of registrants may translate into quite different numbers working as nurses. Furthermore, remaining registered does not necessarily require current employment as a nurse. Nurses ordinarily need to demonstrate 450 hours of professional practice over three years, which may include work in education, management or research (NMC, 2019).

The information available to researchers has shaped what is known about the employment of nurses. British research has previously drawn on surveys of NMC registrants (Skåtun, 2016), whilst Hjemås and Syse (2023) used Norwegian education and employment records to distinguish patient-centred nursing within health and care services from other work. The latter distinction is useful when considering the provision of direct care but working outside a health service is not necessarily synonymous with working outside nursing. Equally, knowing someone’s occupation does not establish whether they remain registered to practise.

Records held by the Nursing and Midwifery Council have recently been linked to Census 2021 (NMC, 2024). This provides an opportunity to examine several aspects of nursing employment that have often been considered separately. Whilst professional registers provide information about those eligible to practise, the census enables us to establish whether these individuals are in employment, the occupations in which they work and the hours they work. Furthermore, bringing together information about nurses’ professional backgrounds and their social circumstances enables us to examine the extent to which the relationship between registration and nursing employment differs between groups of nurses. By considering both the extent to which registered nurses work as nurses and what work they undertake when employed elsewhere, we seek to contribute to an understanding of the supply of nurses and the careers of those educated to practise. We sought to answer three research questions:

1. What proportion of registered nurses were in employment in 2021 and, among those in employment, what proportion held a main occupation classified as nursing? How did working hours differ between those employed in nursing and other occupations?
2. Among registered nurses in employment, what social and professional characteristics were associated with employment in a nursing occupation?
3. What other occupations were held by registered nurses employed outside nursing occupations?

These questions are of note to UK policy makers and planners. They also have implications for education and recruitment, potentially highlighting the diversity of careers opened by a nursing degree. These issues have resonance internationally given widespread nursing shortages. The potential of linked administrative data is also both innovative and highlights ways forward in understanding the social dimensions of nursing professions and workforces.

## 2. Methods

### 2.1. Study design and data sources

We undertook a cross-sectional study using the Nursing and Midwifery Council (NMC) register extract of March 2021 linked to the 2021 national census, conducted in England and Wales on 21 March 2021 (Office for National Statistics, 2026b). The NMC register provided information about nurses’ professional backgrounds, whilst the census contributed information about employment and social circumstances. Details of the linked data are available in the accompanying user guide (Atherton and Jamieson, 2026).

Linkage was undertaken by the Office for National Statistics (ONS) using deterministic and probabilistic matching. Census occupation and industry codes were used to filter some lower-confidence matches. Following clerical review, the ONS estimated the precision and recall of the original linkage to be 99.95% and 94.87%, respectively (Office for National Statistics, 2026c).

### 2.2. Study population

Initial examination of the March 2021 register extract identified a shortfall in records when comparisons were made with figures published by the NMC. We therefore drew on a subsequent extract of the register from March 2022. Registrants present in the 2022 extract but absent from the 2021 extract were included where their recorded month and year of initial registration indicated that they had first registered by March 2021. Original records were retained and duplicates removed. The code used to reconstruct the register is available elsewhere (Jamieson and Atherton, 2026).

We included nursing registrants aged 21 years or older whose NMC-recorded residence was in England or Wales and whose records were linked to Census 2021. Those registered as both nurses and midwives (dual registered) were included, whilst those registered solely as midwives or nursing associates were excluded. The study population therefore comprised all registrants in the reconstructed linked data who met these criteria.

### 2.3. Variables

#### Employment and occupation

We distinguished between whether registered nurses were in employment and, where they were, whether they worked as nurses. Employment was determined using census information on economic activity in the week preceding the census.

Information collected through the census about people’s main job is used to classify occupations according to the Standard Occupational Classification 2020. This classification groups jobs according to the work undertaken and the skills required, rather than the professional qualifications held by those undertaking them (Office for National Statistics, 2026d, 2026e).

We identified registrants as working as nurses where their main job was classified within one of six occupational codes: registered community nurses, registered specialist nurses, registered nurse practitioners, registered mental health nurses, registered children’s nurses and other registered nursing professionals (SOC 2020 codes 2232-2237). All other valid occupational codes were treated as occupations other than nursing, including midwifery (code 2231).

This approach enabled us to identify those working in nursing occupations irrespective of the sector in which they worked. It did not, however, establish whether they were involved in direct patient care, whether those working in other occupations drew on their nursing expertise, or whether nursing work was undertaken in addition to their main job. We also examined the number of hours registrants usually worked each week in their main job, including paid and unpaid overtime (Office for National Statistics, 2026a).

#### Social and professional characteristics

We drew on three characteristics from the NMC register to examine differences in employment according to nurses’ professional backgrounds: where they initially trained, how long ago they first registered and the fields in which they were registered. These characteristics were of interest given the differences in employment opportunities that may be available to nurses at different stages of their careers and with different professional qualifications. Time since initial registration was derived from the recorded month and year of first registration. As nurses may be registered in more than one field, each of the four fields was represented by a separate variable indicating whether someone held registration in that field.

We drew on census information about age, sex, ethnic group and country of birth to examine differences in nursing employment between population groups. Sex was measured using the census categories of female and male. We also considered circumstances that may be relevant to the work nurses undertake, including marital or civil partnership status, dependent children, unpaid caring responsibilities, general health and disability. Country of residence and urban-rural residence were included to examine geographical differences in employment.

For the regression analyses, we combined the two categories of disability in which respondents reported limitations to their daily activities. We also combined categories of unpaid caring responsibilities to distinguish those providing no unpaid care, 1-19 hours, 20-49 hours and 50 or more hours of unpaid care per week. The definitions, analytical categories and reference groups for each variable are provided in Supplementary Table S4.

### 2.4. Statistical analysis

To address our first research question, we calculated the proportion of registered nurses in employment and, among those employed with a valid occupational classification, the proportion working as nurses, from census responses. We also examined usual working hours separately for those working as nurses and those working in other occupations.

To address our second research question, we used binary logistic regression to examine the characteristics of employed registrants associated with working in a nursing occupation. We initially generated unadjusted odds ratios, working as a nurse against working in another occupation. However, there are limitations to considering these characteristics in isolation with one characteristic confounding others. Nurses who have been registered for longer will generally be older, for example, whilst age may also be associated with health and responsibilities outside work. Differences in nursing employment observed in relation to one characteristic may therefore partly reflect differences in other characteristics.

We consequently fitted a multivariable model including all the social and professional characteristics described above. This enabled us to examine the extent to which differences between groups remained apparent when other measured characteristics were considered. Both age and time since initial registration were modelled categorically. Working hours were examined descriptively but not included in the regression models, as we were interested in differences in occupational employment rather than differences conditional on the hours worked in those occupations.

We report unadjusted and adjusted odds ratios with 95% confidence intervals (Supplementary Table S2). However, differences in odds can be difficult to interpret, particularly where the outcome is common. We therefore also calculated adjusted average marginal effects using the marginaleffects package in R (Arel-Bundock et al., 2024). These were calculated as differences in predicted probabilities between each category and its reference category, averaged across the complete-case analytical population and expressed in percentage points (Supplementary Table S3). Given the statistical properties of odds ratios, changes between unadjusted and adjusted estimates were not attributed solely to differences in the distribution of other characteristics (Schuster et al., 2021).

Both the unadjusted and adjusted models used the same sample of registrants with complete information on all explanatory variables. The availability of information on each characteristic and the number of registrants included in the regression analyses are reported in Supplementary Table S5. To address our third research question, we identified the 20 most frequently recorded main occupations among registered nurses employed in occupations other than nursing.

### 2.5. Ethics and data governance

Ethical approval was obtained from the Edinburgh Napier University School of Health and Social Care Ethics Committee (SHSC3570064). The study was approved under ONS Secure Research Service project 3000334.

Analyses were undertaken within the ONS Secure Research Service using de-identified individual-level data accessible only to authorised researchers. All outputs underwent statistical disclosure control before release for publication. Counts and percentages were rounded independently, and small counts were suppressed where required. Consequently, some reported counts and percentages may not sum to the corresponding totals.

## 3. Results

### 3.1. Study population

Following reconstruction of the March 2021 NMC register, 615,025 registrants had a recorded residence in England or Wales, of whom 561,005 (91.2%) were linked to Census 2021. Of these, 526,295 met the criteria for inclusion in the study (Figure 1). Complete information on the characteristics examined was available for 499,190 (99.1%) of those in employment, with missing information on country of initial training accounting for most exclusions from the regression analyses (Figure 1).

**Figure 1:**
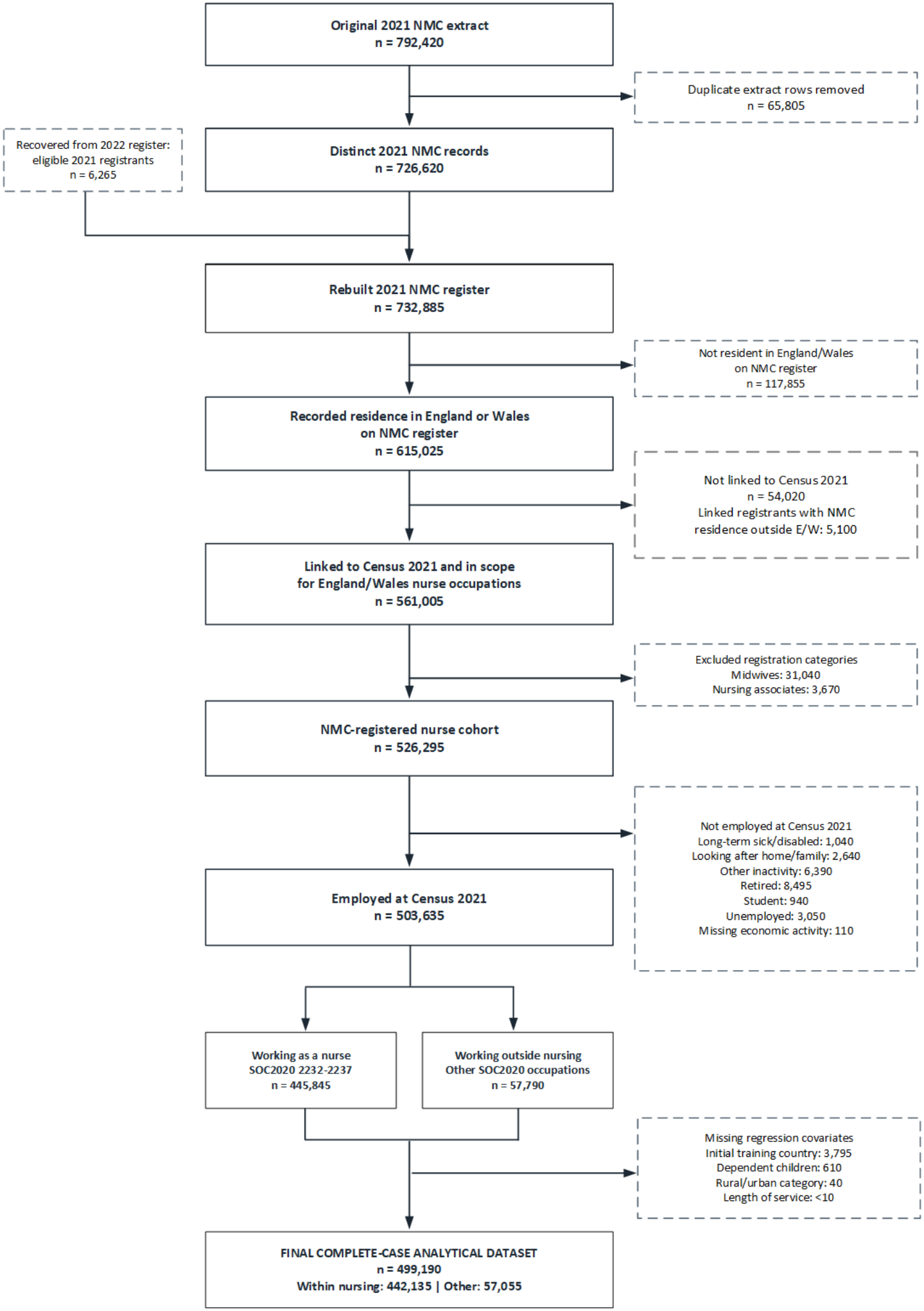
Construction of the study population from the Nursing and Midwifery Council register and Census 2021.

### 3.2. Employment as a nurse

Most registered nurses were in employment (503,635; 95.7%). Retirement was the most frequently recorded category of economic inactivity, whilst relatively few registrants were unemployed (3,050), as can be seen in Figure 1. Information on economic activity was missing for 110 registrants. Among those in employment, nearly nine in ten held a main occupation classified as nursing (445,845; 88.5%), with the remainder working in other occupations (57,790; 11.5%).

Those employed outside nursing occupations were typically older and had been registered for longer than those employed in nursing occupations. The composition of the two groups also differed according to field of nursing registration and country of initial training. Mental health and learning disability nursing registration were more common among those employed in other occupations, whilst training outside the United Kingdom, European Union and European Economic Area was more common among those employed in nursing occupations (Table 1).

**Table 1:** Demographic and professional characteristics of employed nursing registrants by main occupation, England and Wales, 2021.

| Characteristic | Nursing occupation<br>(n = 445,845) | Other occupation<br>(n = 57,790) |
|---|---|---|
| Age, years, median (IQR) | 45 (34-54) | 50 (42-56) |
| Sex, % |  |  |
| Female | 89.0 | 83.0 |
| Male | 11.0 | 17.0 |
| Ethnic group, % |  |  |
| White | 74.0 | 82.0 |
| Asian | 13.0 | 5.0 |
| Black | 11.0 | 10.0 |
| Mixed | 1.5 | 1.5 |
| Other | 1.5 | 1.0 |
| Country of birth, % |  |  |
| UK-born | 70.0 | 79.0 |
| Born outside UK | 30.0 | 21.0 |
| Country of initial training, % |  |  |
| England | 77.0 | 85.0 |
| Wales | 5.0 | 4.5 |
| Scotland | 1.0 | 1.5 |
| Northern Ireland | 0.0 | 0.5 |
| Inside EU/EEA (outside UK) | 4.0 | 2.5 |
| Outside EU/EEA (outside UK) | 13.0 | 5.0 |
| Time since initial registration, years, median (IQR) | 15 (7-25) | 23 (14-33) |
| Field of nursing registration, % |  |  |
| Adult nursing | 78.0 | 70.0 |
| Children’s nursing | 8.0 | 6.0 |
| Mental health nursing | 12.0 | 20.0 |
| Learning disability nursing | 2.0 | 4.5 |
| Usual weekly working hours, % |  |  |
| 0-15 hours | 4.0 | 5.5 |
| 16-30 hours | 25.5 | 18.5 |
| 31-48 hours | 67.0 | 66.0 |
| 49+ hours | 3.5 | 10.5 |

Note. Percentages are within occupational groups among available observations and independently rounded. Nursing occupations: Standard Occupational Classification 2020 codes 2232-2237. Fields may overlap. IQR, interquartile range; UK, United Kingdom; EU, European Union; EEA, European Economic Area. Full counts and denominators: Supplementary Table S1.

Although approximately two-thirds of both groups worked between 31 and 48 hours per week, working between 16 and 30 hours was more common among those employed in nursing occupations (25.5% compared with 18.5%). Conversely, working 49 hours or more per week was around three times as common among those working in other occupations (10.5% compared with 3.5%). The full distribution of social and professional characteristics is provided in Supplementary Table S1.

### 3.3. Characteristics associated with employment as a nurse

Employment in nursing occupations was generally less common among those who had been registered for longer. This pattern remained apparent when other characteristics, including age, were considered, with little adjusted difference apparent between those first registered within the preceding year and those registered for one to four years. Beyond this, differences became progressively larger. The adjusted probability of employment in a nursing occupation was 18.71 percentage points lower among those first registered 30 or more years previously than among those first registered within the preceding year (95% confidence interval [CI] *−*19.29 to *−*18.13; Figure 2).

**Figure 2:**
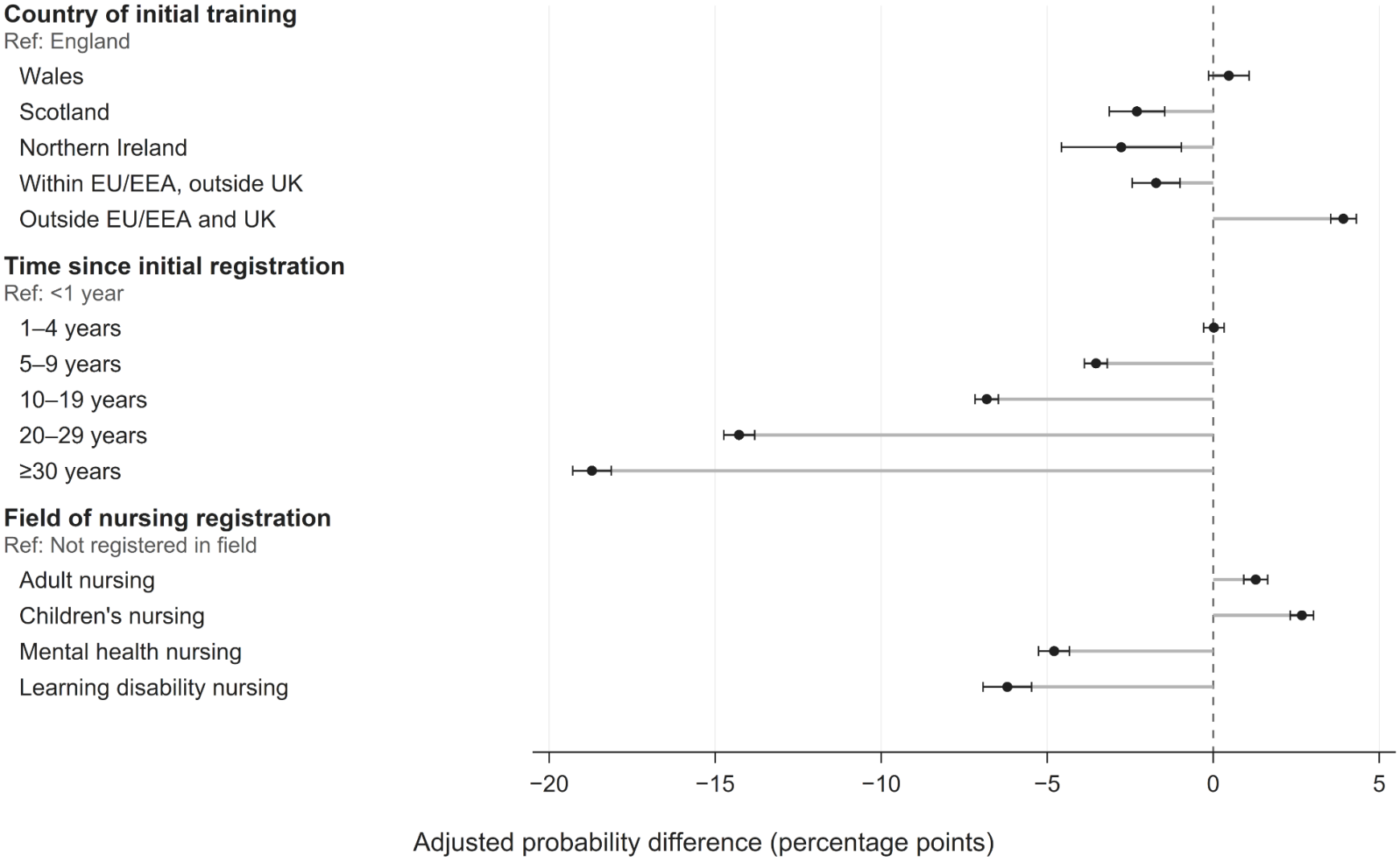
Adjusted differences in the probability of employment in a nursing occupation by professional characteristics.

The relationship between registration and occupational employment differed according to nurses’ professional backgrounds. Those registered in adult or children’s nursing had a higher adjusted probability of employment in nursing occupations than those not registered in the respective field, whilst the opposite was apparent for mental health and learning disability nursing. The differences were particularly pronounced for the latter two fields, with adjusted probability differences of *−*4.79 (95% CI *−*5.26 to *−*4.33) and *−*6.20 (95% CI *−*6.93 to *−*5.47) percentage points, respectively.

Where nurses had trained also mattered. Those trained outside the United Kingdom, European Union and European Economic Area had a higher probability of employment in nursing occupations than those trained in England, even after other characteristics were considered (adjusted difference: 3.92 percentage points; 95% CI 3.54 to 4.31). The same was not true of those trained within the European Union or European Economic Area, outside the United Kingdom, whose odds of employment in nursing occupations were higher than those trained in England in the unadjusted analysis but lower following adjustment (Figure 2; Supplementary Table S2).

Considering nurses’ characteristics together provided a rather different account of some of the differences between groups. Whilst male registrants had lower odds of employment in nursing occupations than female registrants in both the unadjusted and adjusted analyses, the higher unadjusted odds among those born outside the United Kingdom were no longer apparent following adjustment. The adjusted difference in probability according to country of birth was close to zero (0.08 percentage points; 95% CI *−*0.28 to 0.45), in contrast to the differences observed according to country of initial training. Similarly, Black registrants had higher odds of employment in nursing occupations than White registrants in the unadjusted analysis but lower odds in the adjusted analysis (Figure 3, panel A; Supplementary Table S2).

**Figure 3:**
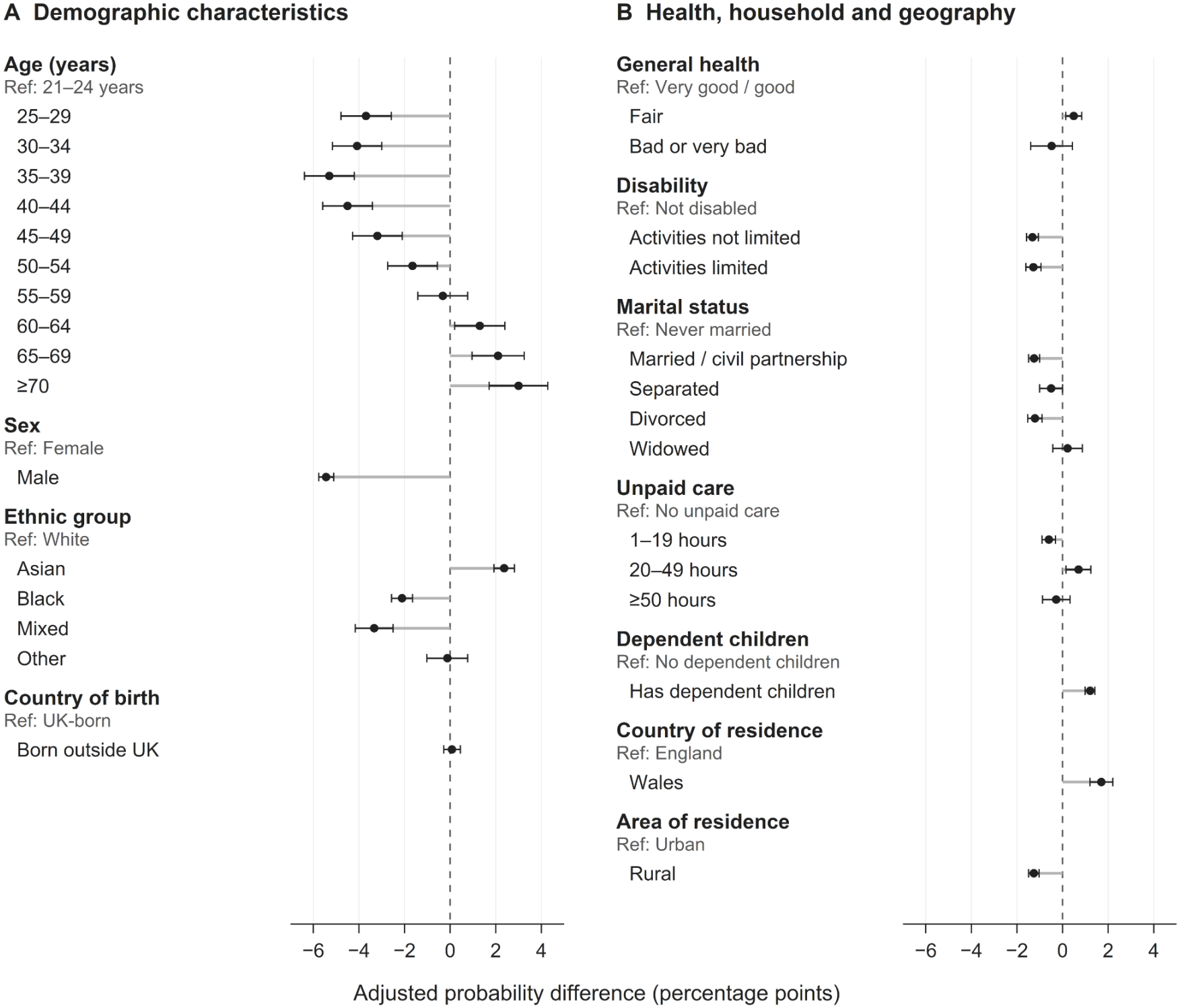
Adjusted differences in the probability of employment in a nursing occupation by demographic, health, household and geographical characteristics.

The association with age also varied considerably. Whilst all age groups had lower odds of employment in nursing occupations than the youngest group in the unadjusted analysis, this was not consistently the case when other characteristics, including time since initial registration, were considered. For example, among those aged 55-59 years, the odds ratio relative to those aged 21-24 years changed from 0.11 (95% CI 0.10 to 0.12) in the unadjusted analysis to 0.96 (95% CI 0.84 to 1.10) following adjustment. Among those aged 60 years or more, the direction of the association was reversed. The adjusted pattern according to age thus differed considerably from that observed for time since initial registration.

Associations with household, health and geographical characteristics were generally smaller. Whilst those with dependent children had a slightly higher adjusted probability of employment in nursing occupations, there was no consistent relationship between the amount of unpaid care undertaken and occupational employment. Those reporting a disability had a slightly lower adjusted probability of employment in nursing occupations, irrespective of whether their daily activities were limited. Geographical differences were also relatively small, with a lower adjusted probability of employment in nursing occupations among those residing in rural rather than urban areas, and a higher probability among those residing in Wales rather than England (Figure 3, panel B).

### 3.4. Other occupations held by registered nurses

Many of the occupations held by registered nurses employed outside nursing occupations were closely associated with health, social care and education. Around one-quarter worked as managers or directors of health or public health services, or as managers or proprietors of residential, day or domiciliary care services. Employment in higher education teaching, midwifery and other health professions was also common. It is worth noting that nurses registered as both nurses and midwives were included in our study, with employment in midwifery classified separately from employment in nursing. Together, these five occupational groups accounted for approximately 45% of registered nurses working in other occupations (Table 2).

**Table 2:** Most frequent main occupations among nursing registrants employed outside nursing occupations, England and Wales, 2021.

| Main occupation | n | % |
|---|---|---|
| Health services and public health managers and directors | 10,440 | 18.0 |
| Higher education teaching professionals | 4,185 | 7.0 |
| Residential, day and domiciliary care managers and proprietors | 4,130 | 7.0 |
| Midwifery nurses | 3,880 | 6.5 |
| Other health professionals not elsewhere classified | 3,670 | 6.5 |
| Nursing auxiliaries and assistants | 2,005 | 3.5 |
| Care workers and home carers | 1,640 | 3.0 |
| Other vocational and industrial trainers | 1,380 | 2.5 |
| Psychotherapists and cognitive behaviour therapists | 1,370 | 2.5 |
| Generalist medical practitioners | 1,175 | 2.0 |
| Social services managers and directors | 1,080 | 2.0 |
| Quality assurance and regulatory professionals | 955 | 1.5 |
| Specialist medical practitioners | 950 | 1.5 |
| Welfare and housing associate professionals not elsewhere classified | 885 | 1.5 |
| Cleaners and domestics | 805 | 1.5 |
| Welfare professionals not elsewhere classified | 730 | 1.5 |
| Human resource managers and directors | 575 | 1.0 |
| Health and safety managers and officers | 575 | 1.0 |
| Health associate professionals not elsewhere classified | 510 | 1.0 |
| Senior care workers | 505 | 1.0 |
| All remaining occupations | 16,345 | 28.5 |
| Total | 57,790 | 100.0 |

Note. Denominator: 57,790 registrants employed outside nursing occupations. Counts and percentages are independently rounded; percentages may not sum to 100. Occupations are Standard Occupational Classification 2020-unit groups. Midwifery is classified separately from nursing.

Not all those working in other occupations were, however, employed in professional or managerial roles. There were 2,005 registered nurses working indicated as nursing auxiliaries or assistants (roles that do not require professional registration), 1,640 as care workers or home carers and 505 as senior care workers. Together, these accounted for approximately 7% of registered nurses working in other occupations (4,150 registrants), or 0.8% of all employed nursing registrants. Although closely associated with the work of nurses, these are occupations for which nursing registration is not ordinarily required.

## 4. Discussion

Most registered nurses in our study were in employment at the time of the census and, of those in employment, nearly nine in ten held a main occupation classified as nursing. Many of those working in other occupations were employed in health, social care and education. The relationship between professional registration and nursing employment also differed considerably according to nurses’ professional backgrounds. In considering how the supply of nurses might be increased, it is therefore important to understand not only how many of those registered to practise work as nurses, but also what work is undertaken by those who do not.

Management was a particularly common occupation among registered nurses employed outside nursing. Earlier research in Australia similarly identified management as an occupational destination for nurses pursuing other careers, with nurses considering their nursing experience valuable in securing subsequent employment (Duffield and Franks, 2002; Duffield et al., 2004a). More recently, Hjemås and Syse (2023) questioned whether nurses working outside patient-centred nursing in Norway constituted a reserve of nurses who could be drawn upon to increase the provision of care. Whereas their analysis distinguished patient-centred nursing from other work, we distinguished nursing occupations from other occupations among those currently registered to practise. Our findings suggest that, even amongst those eligible to practise, employment outside nursing encompasses quite different kinds of work. Some of this work, particularly in management and education, may be important to the provision of nursing care. It would therefore be difficult to regard all such employment as a loss of nursing expertise.

That registered nurses employed outside nursing occupations had typically been registered for longer is of interest in considering their careers. Research has identified differences in the importance of working conditions, personal circumstances and opportunities for professional development at different career stages (Barron and West, 2005; Ejebu et al., 2024). Nurses who have been registered for longer may have had greater opportunities to pursue other kinds of work, but also more opportunities to encounter circumstances that made continuing in nursing employment difficult. In keeping with earlier research identifying an association between time since graduation and employment outside nursing (Black et al., 2010), we found pronounced differences according to time since initial registration. However, the pattern observed according to age was rather different when other characteristics were considered. Whilst age and registration history are closely related, they may tell us quite different things about nurses’ employment. It remains unclear to what extent the differences according to registration history reflect the circumstances encountered over nurses’ careers or differences between successive cohorts entering the profession.

The employment of over 4,000 registered nurses in care-support occupations raises rather different questions from the employment of nurses in management or higher education. Although the work undertaken in these occupations is closely associated with that of nurses, nursing registration is not ordinarily required. Research has identified both dissatisfaction with nursing employment and the opportunities afforded by other occupations as reasons why nurses work elsewhere (Black et al., 2008; Duffield et al., 2004b). It may be that some nurses prefer the responsibilities or working arrangements associated with care-support occupations, whilst others encounter difficulties securing or continuing in nursing posts. Some jobs may also have been incorrectly classified. Importantly, these possibilities have quite different implications for how nursing provision might be increased. The circumstances of nurses who wish to work in nursing occupations but are unable to do so warrant particular attention.

The relationship between registration and occupational employment also differed according to field of nursing registration. Of note were the lower adjusted probabilities of employment in nursing occupations among registrants in mental health and learning disability nursing. Research examining changes in the mental health nursing workforce in England has documented changes in the settings in which mental health nurses work (Brimblecombe, 2023). It may be that the qualifications held by nurses registered in different fields lend themselves to different kinds of occupational employment. However, we examined whether nurses worked in any nursing occupation, rather than whether they worked within the field in which they were registered. The lower probabilities observed for some fields should not, therefore, be interpreted as estimates of retention within those fields.

The distinction between where nurses were born and where they initially trained was also apparent when their characteristics were considered together. Whilst there was little adjusted difference according to country of birth, differences according to country of initial training remained. Furthermore, the contrasting associations observed for those trained within and outside the European Union or European Economic Area, excluding the United Kingdom, illustrate the limitations of considering internationally trained nurses as a single group. Differences according to ethnicity also changed considerably following adjustment. These findings suggest that examining nurses’ demographic characteristics without considering their professional backgrounds may provide a limited understanding of differences in occupational employment.

In interpreting these differences, it is important to consider what employment outside nursing might mean for the individual nurse. The lower probability of employment in nursing occupations among men is consistent with earlier research in the United States (Black et al., 2010; Nooney et al., 2010). Research in the United Kingdom has also identified differences in opportunities for career progression according to sex, ethnicity and country of training (Punshon et al., 2019; Johnson et al., 2021; Pressley et al., 2023). Whether such differences extend to the opportunities available to pursue careers beyond nursing remains unclear. What might be considered a favourable outcome by those planning the nursing workforce need not necessarily be a favourable outcome for the individual nurse.

Differences according to health and household circumstances were generally smaller. It is worth noting, however, that we examined these characteristics among nurses who were already in employment. Nooney et al. (2010) identified different characteristics associated with changing occupation and withdrawing from employment altogether, whilst Pora (2025) found motherhood to be more closely associated with part-time working in French hospitals than with leaving hospital nursing. Relatively small differences in occupational employment should not, therefore, be taken to indicate that health and household circumstances are unimportant to nursing labour supply.

### 4.1. Implications for nursing workforce planning

When considering how many nurses need to be educated to meet future workforce requirements, account needs to be taken of the extent to which those subsequently registered work in nursing occupations. Our findings illustrate the limitations of applying a single estimate of occupational participation to all registered nurses. In particular, the proportion of the existing registered workforce employed in nursing occupations should not be taken as an estimate of the proportion of newly qualified nurses who will enter nursing employment. The differences according to registration history and field of nursing registration are important in this regard. Furthermore, the differences in working hours observed in our study illustrate why increases in the number of nurses need not translate into proportionate increases in the working time available to nursing services (Antonazzo et al., 2003; Hanel et al., 2014).

A rather different question concerns the extent to which those already registered might be drawn upon to increase professional nursing provision. Research using Canadian registration records has shown considerable variation in the likelihood of returning to nursing according to nurses’ employment circumstances (Alameddine et al., 2011). Knowing how many registered nurses work in other occupations tells us little about how many would be willing or able to take up nursing posts. The occupations they already hold are important both in considering how they might be encouraged to do so and in understanding the consequences for the services in which they currently work.

Where professional registration records are used to inform workforce planning, as is the case in many countries, linking them to occupational information enables a distinction to be made between the number of people eligible to practise and the work they undertake. Such information is important not only in estimating the supply of nurses, but also in understanding how the skills acquired through nursing education are used across the wider economy.

### 4.2. Strengths and limitations

A strength of this study is that we were able to establish both professional registration and occupational employment for a large population of nurses. Neither professional registration records nor census data alone would have enabled us to do so. Furthermore, bringing together information about nurses’ professional backgrounds and their social circumstances enabled us to consider these characteristics alongside one another rather than in isolation.

Although linkage coverage was high, differences between linked and unlinked registrants may have affected our estimates. Of relevance to this study is the use of occupational and industry information in resolving some lower-confidence matches, which may have affected the representation of registrants working in other occupations. Reconstructing the register using a subsequent extract may also have been less successful in recovering omitted records for those who had ceased to be registered by March 2022. Our findings do not account for those with nursing qualifications who had relinquished their registration before the study period. Whilst complete information on the characteristics examined in the regression analyses was available for over 99% of employed registrants, we cannot exclude the possibility that those with incomplete information differed from those included.

Our distinction between nursing and other occupations was dependent upon how individuals’ main jobs were classified using SOC2020. Whilst this enabled us to identify employment in nursing occupations irrespective of the sector in which individuals worked, we could not establish whether their work involved direct patient care, whether nursing expertise was used in other occupations or whether nursing was undertaken in addition to their main job. Nor could we establish the extent to which employment in other occupations reflected the possession of additional professional qualifications or inaccuracies in occupational classification.

Age and time since initial registration were of interest for different reasons, although the two are necessarily related. Some combinations of these characteristics are unlikely or impossible, and the adjusted probability differences should be understood as model-based summaries that may extend beyond combinations observed in our population. Furthermore, time since initial registration does not necessarily represent time spent working as a nurse.

Our analysis provides an account of the characteristics associated with occupational employment rather than the reasons why nurses undertake kinds of work. We were unable to examine occupational transitions or establish the roles of previous employment, working conditions and nurses’ preferences in determining their current occupations. Furthermore, the census was undertaken during the COVID-19 pandemic, when employment circumstances were unusual. Linking registration records to subsequent information about employment would enable examination of how nurses move between nursing occupations, other occupations and periods outside employment. Research examining nurses’ reasons for undertaking different kinds of work would complement such analyses.

The data used highlight the potential of linked administrative records. These data already exist and alone have considerable potential for research. When linked to other data sources, the range of questions that can be addressed increases considerably. The medical profession in the UK has taken advantage of such approaches using the UK Medical Education Database (UKMED) (for example, Kumwenda et al., 2018; Fletcher et al., 2026; Rowlingson et al., 2026). The development of the NMC–Census England and Wales dataset creates an opportunity for nursing. This creates a means by which previously largely overlooked social dimensions of nurses’ lives and their implications for careers can be brought into focus.

## 5. Conclusion

In this study, we have examined not only the extent to which registered nurses work as nurses, but also what work they undertake when employed in other occupations. Whilst nearly nine in ten employed nursing registrants held a main occupation classified as nursing, the extent to which this was the case differed considerably according to their professional backgrounds. It is important, however, to consider what employment outside nursing means for both the profession and the individual nurse. Many of those working in other occupations may continue to draw upon their nursing expertise, whilst others undertake work for which nursing registration is not ordinarily required. In considering how the supply of nurses might be increased, we would therefore encourage greater attention to the work that registered nurses already undertake, rather than simply whether they work as nurses.

## CRediT authorship contribution statement

**Michelle Jamieson:** Conceptualization, Data curation, Formal analysis, Investigation, Methodology, Project administration, Resources, Software, Validation, Visualization, Writing – original draft, Writing – review & editing.

**Iain Atherton:** Conceptualization, Data curation, Funding acquisition, Investigation, Methodology, Project administration, Resources, Supervision, Writing – original draft, Writing – review & editing.

## 8. Data availability

The data used in this study are not publicly available. Access to the linked Nursing and Midwifery Council register and Census 2021 data is subject to approval through the Office for National Statistics Secure Research Service and the relevant data access and governance arrangements. Dataset information is available at https://doi.org/10.57906/04mq-bj53.

## Data Availability

https://doi.org/10.5281/zenodo.20023960

## Acknowledgements

We gratefully acknowledge the Nursing and Midwifery Council and the Office for National Statistics for facilitating access to the linked data used in this study.

