## Supplementary material for "What occupations do registered nurses hold? A cross-sectional study of linked register and census data in England and Wales"


**Michelle Jamieson**[1,2,*]

**Iain Atherton**[1,2]

[1] School of Health and Social Care, Edinburgh Napier University, Sighthill Campus, 9 Sighthill Court, Edinburgh, EH11 4BN, United Kingdom

[2] Administrative Data Research Scotland (ADR Scotland), The University of Edinburgh, Edinburgh Futures Institute (EFI), 1 Lauriston Place, Edinburgh, EH3 9EF, United Kingdom

Corresponding author: m.jamieson2@napier.ac.uk



8 December 2026



**Abstract**

Supplementary Tables S1–S5 accompanying the preprint.



*Keywords*: Nurses, Nursing Staff, Health Workforce, Employment, Career Mobility, Personnel Staffing and Scheduling, Census.

**Table S1:** Full characteristics of employed nursing registrants by main occupation.

| Characteristic | Nursing occupation | Other occupation | Available n |
| --- | --- | --- | --- |
| Age, years, median (IQR) | 45 (34-54) | 50 (42-56) | 503,635 |
| Age group (years) | | | 503,635 |
| 21-24 | 13,250 (3.0) | 295 (0.5) | |
| 25-29 | 42,005 (9.5) | 1,970 (3.5) | |
| 30-34 | 57,435 (13.0) | 4,085 (7.0) | |
| 35-39 | 49,190 (11.0) | 5,115 (9.0) | |
| 40-44 | 54,500 (12.0) | 6,870 (12.0) | |
| 45-49 | 63,180 (14.0) | 9,225 (16.0) | |
| 50-54 | 63,235 (14.0) | 11,270 (20.0) | |
| 55-59 | 57,705 (13.0) | 11,480 (20.0) | |
| 60-64 | 33,890 (7.5) | 5,730 (10.0) | |
| 65-69 | 9,160 (2.0) | 1,410 (2.5) | |
| 70+ | 2,295 (0.5) | 345 (0.5) | |
| Sex | | | 503,635 |
| Female | 398,150 (89.0) | 48,240 (83.0) | |
| Male | 47,695 (11.0) | 9,555 (17.0) | |
| Ethnic group | | | 503,635 |
| White | 328,885 (74.0) | 47,480 (82.0) | |
| Asian | 56,985 (13.0) | 2,995 (5.0) | |
| Black | 47,215 (11.0) | 5,705 (10.0) | |
| Mixed | 6,540 (1.5) | 995 (1.5) | |
| Other | 6,215 (1.5) | 615 (1.0) | |
| Country of birth | | | 503,635 |
| UK-born | 312,805 (70.0) | 45,680 (79.0) | |
| Born outside UK | 133,040 (30.0) | 12,110 (21.0) | |
| Marital status | | | 503,635 |
| Never married | 131,450 (29.0) | 11,445 (20.0) | |
| Married or civil partnership | 244,135 (55.0) | 35,275 (61.0) | |
| Separated | 14,030 (3.0) | 1,865 (3.0) | |
| Divorced | 48,875 (11.0) | 8,230 (14.0) | |
| Widowed | 7,355 (1.5) | 970 (1.5) | |
| General health | | | 503,635 |
| Very good or good | 412,370 (92.0) | 52,540 (91.0) | |
| Fair | 29,945 (6.5) | 4,615 (8.0) | |
| Bad or very bad | 3,530 (1.0) | 635 (1.0) | |
| Disability | | | 503,635 |
| Not disabled | 348,015 (78.0) | 41,750 (72.0) | |
| Activities not limited | 55,100 (12.0) | 9,065 (16.0) | |
| Limited a little | 37,295 (8.5) | 5,975 (10.0) | |
| Limited a lot | 5,435 (1.0) | 1,000 (1.5) | |
| Unpaid care | | | 503,635 |
| No unpaid care | 391,385 (88.0) | 48,695 (84.0) | |
| 1-9 hours | 26,965 (6.0) | 5,135 (9.0) | |
| 10-19 hours | 8,170 (2.0) | 1,360 (2.5) | |
| 20-34 hours | 4,915 (1.0) | 675 (1.0) | |
| 35-49 hours | 6,005 (1.5) | 655 (1.0) | |
| 50+ hours | 8,400 (2.0) | 1,270 (2.0) | |
| Dependent children | | | 503,025 |
| No dependent children | 242,575 (54.0) | 34,205 (59.0) | |
| Has dependent children | 202,705 (46.0) | 23,540 (41.0) | |
| Area of residence | | | 503,020 |
| Urban | 372,900 (84.0) | 45,485 (79.0) | |
| Rural | 72,380 (16.0) | 12,255 (21.0) | |
| Country of initial training | | | 499,840 |
| England | 339,315 (77.0) | 48,740 (85.0) | |
| Wales | 22,555 (5.0) | 2,685 (4.5) | |

| Characteristic | Nursing occupation | Other occupation | Available n |
| --- | --- | --- | --- |
| Scotland | 4,215 (1.0) | 935 (1.5) | |
| Northern Ireland | 830 (0.0) | 210 (0.5) | |
| Inside EU/EEA (outside UK) | 16,950 (4.0) | 1,535 (2.5) | |
| Outside EU/EEA (outside UK) | 58,875 (13.0) | 2,995 (5.0) | |
| Time since initial registration, years, median (IQR) | 15 (7-25) | 23 (14-33) | 503,635 |
| Time since initial registration | | | 503,635 |
| <1 years | 15,025 (3.5) | 480 (1.0) | |
| 1-4 years | 71,185 (16.0) | 2,380 (4.0) | |
| 5-9 years | 72,235 (16.0) | 6,065 (10.0) | |
| 10-19 years | 140,790 (32.0) | 15,840 (27.0) | |
| 20-29 years | 65,915 (15.0) | 14,230 (25.0) | |
| 30+ years | 80,695 (18.0) | 18,795 (33.0) | |
| Adult nursing | 349,325 (78.0) | 40,680 (70.0) | 503,635 |
| Children's nursing | 36,465 (8.0) | 3,400 (6.0) | 503,635 |
| Mental health nursing | 51,590 (12.0) | 11,310 (20.0) | 503,635 |
| Learning disability nursing | 9,825 (2.0) | 2,620 (4.5) | 503,635 |
| Usual weekly working hours | | | 503,635 |
| 0-15 hours | 17,665 (4.0) | 3,080 (5.5) | |
| 16-30 hours | 114,765 (25.5) | 10,585 (18.5) | |
| 31-48 hours | 298,730 (67.0) | 38,105 (66.0) | |
| 49+ hours | 14,680 (3.5) | 6,020 (10.5) | |
| Country of residence | | | 503,635 |
| England | 417,645 (94.0) | 54,530 (94.0) | |
| Wales | 28,200 (6.5) | 3,260 (5.5) | |

Note. Values are n (%) unless specified. Group denominators: 445,845 and 57,790. Available n is the source-reported total across groups. Field indicators may overlap. IQR, interquartile range; UK, United Kingdom; EU, European Union; EEA, European Economic Area.

**Table S2:** Unadjusted and adjusted odds ratios for employment in a nursing occupation.

| Characteristic | Unadjusted OR (95% CI) | Adjusted OR (95% CI) |
|---|---|---|
| Age (years) | | |
| 21-24 | 1.00 (Ref.) | 1.00 (Ref.) |
| 25-29 | 0.47 (0.41-0.53) | 0.67 (0.59-0.77) |
| 30-34 | 0.31 (0.27-0.35) | 0.65 (0.57-0.74) |
| 35-39 | 0.21 (0.19-0.24) | 0.58 (0.51-0.67) |
| 40-44 | 0.17 (0.15-0.20) | 0.63 (0.55-0.71) |
| 45-49 | 0.15 (0.13-0.17) | 0.71 (0.62-0.81) |
| 50-54 | 0.12 (0.11-0.14) | 0.83 (0.73-0.94) |
| 55-59 | 0.11 (0.10-0.12) | 0.96 (0.84-1.10) |
| 60-64 | 0.13 (0.12-0.15) | 1.19 (1.03-1.36) |
| 65-69 | 0.14 (0.12-0.16) | 1.33 (1.15-1.54) |
| 70+ | 0.14 (0.12-0.17) | 1.54 (1.28-1.84) |
| Sex | | |
| Female | 1.00 (Ref.) | 1.00 (Ref.) |
| Male | 0.60 (0.59-0.62) | 0.61 (0.59-0.62) |
| Ethnic group | | |
| White | 1.00 (Ref.) | 1.00 (Ref.) |
| Asian | 2.75 (2.64-2.85) | 1.31 (1.24-1.39) |
| Black | 1.20 (1.17-1.24) | 0.81 (0.78-0.85) |
| Mixed | 0.95 (0.89-1.02) | 0.73 (0.68-0.79) |
| Other | 1.46 (1.35-1.60) | 0.99 (0.90-1.08) |
| Country of birth | | |
| UK-born | 1.00 (Ref.) | 1.00 (Ref.) |
| Born outside UK | 1.65 (1.61-1.69) | 1.01 (0.97-1.05) |
| Marital status | | |
| Never married | 1.00 (Ref.) | 1.00 (Ref.) |
| Divorced | 0.52 (0.50-0.53) | 0.88 (0.85-0.91) |
| Married or civil partnership | 0.60 (0.59-0.62) | 0.88 (0.85-0.90) |
| Separated | 0.65 (0.62-0.69) | 0.95 (0.90-1.00) |
| Widowed | 0.66 (0.61-0.70) | 1.02 (0.95-1.10) |
| General health | | |
| Very good or good | 1.00 (Ref.) | 1.00 (Ref.) |
| Fair | 0.82 (0.80-0.85) | 1.05 (1.01-1.09) |
| Bad or very bad | 0.71 (0.65-0.77) | 0.95 (0.87-1.04) |
| Disability | | |
| Not disabled | 1.00 (Ref.) | 1.00 (Ref.) |
| Activities not limited | 0.73 (0.71-0.75) | 0.87 (0.85-0.90) |
| Activities limited | 0.73 (0.71-0.75) | 0.88 (0.85-0.91) |
| Unpaid care | | |
| No unpaid care | 1.00 (Ref.) | 1.00 (Ref.) |
| Lower intensity: 1-19 hours | 0.67 (0.65-0.69) | 0.94 (0.91-0.97) |
| Higher intensity: 20-49 hours | 1.02 (0.96-1.08) | 1.08 (1.02-1.14) |
| Very high intensity: 50+ hours | 0.82 (0.78-0.87) | 0.97 (0.91-1.03) |
| Dependent children | | |
| No dependent children | 1.00 (Ref.) | 1.00 (Ref.) |
| Has dependent children | 1.21 (1.19-1.24) | 1.13 (1.11-1.16) |
| Area of residence | | |
| Urban | 1.00 (Ref.) | 1.00 (Ref.) |
| Rural | 0.72 (0.70-0.73) | 0.88 (0.86-0.90) |

| Characteristic | Unadjusted OR (95% CI) | Adjusted OR (95% CI) |
| --- | --- | --- |
| Country of initial training | | |
| England | 1.00 (Ref.) | 1.00 (Ref.) |
| Inside EU/EEA (outside UK) | 1.58 (1.50-1.67) | 0.85 (0.79-0.90) |
| Northern Ireland | 0.56 (0.48-0.65) | 0.77 (0.66-0.90) |
| Outside EU/EEA (outside UK) | 2.81 (2.71-2.92) | 1.60 (1.52-1.69) |
| Scotland | 0.65 (0.60-0.69) | 0.80 (0.75-0.87) |
| Wales | 1.21 (1.16-1.26) | 1.05 (0.98-1.12) |
| Country of residence | | |
| England | 1.00 (Ref.) | 1.00 (Ref.) |
| Wales | 1.13 (1.09-1.17) | 1.21 (1.14-1.28) |
| Time since initial registration | | |
| <1 years | 1.00 (Ref.) | 1.00 (Ref.) |
| 1-4 years | 0.95 (0.86-1.05) | 1.01 (0.91-1.11) |
| 5-9 years | 0.38 (0.34-0.42) | 0.45 (0.41-0.50) |
| 10-19 years | 0.28 (0.26-0.31) | 0.29 (0.26-0.32) |
| 20-29 years | 0.15 (0.13-0.16) | 0.15 (0.14-0.17) |
| 30+ years | 0.14 (0.12-0.15) | 0.11 (0.10-0.12) |
| Adult nursing | | |
| Not registered in field | 1.00 (Ref.) | 1.00 (Ref.) |
| Registered in field | 1.53 (1.50-1.56) | 1.14 (1.10-1.18) |
| Children's nursing | | |
| Not registered in field | 1.00 (Ref.) | 1.00 (Ref.) |
| Registered in field | 1.43 (1.37-1.48) | 1.36 (1.30-1.42) |
| Mental health nursing | | |
| Not registered in field | 1.00 (Ref.) | 1.00 (Ref.) |
| Registered in field | 0.54 (0.52-0.55) | 0.64 (0.62-0.67) |
| Learning disability nursing | | |
| Not registered in field | 1.00 (Ref.) | 1.00 (Ref.) |
| Registered in field | 0.47 (0.45-0.50) | 0.58 (0.55-0.61) |

Note. Complete-case sample: 499,190. Adjusted estimates are mutually adjusted for all listed variables. OR odds ratio; CI, confidence interval; Ref., reference category; UK, United Kingdom; EU, European Union; EEA, European Economic Area.

**Table S3:** Adjusted average marginal effects for employment in a nursing occupation.

| Contrast | Difference (pp) | 95% CI (pp) |
| --- | --- | --- |
| Age (years) | | |
| 25-29 vs 21-24 | -3.69 | -4.79 to -2.58 |
| 30-34 vs 21-24 | -4.08 | -5.16 to -3.00 |
| 35-39 vs 21-24 | -5.30 | -6.39 to -4.20 |
| 40-44 vs 21-24 | -4.50 | -5.59 to -3.41 |
| 45-49 vs 21-24 | -3.19 | -4.28 to -2.10 |
| 50-54 vs 21-24 | -1.65 | -2.74 to -0.56 |
| 55-59 vs 21-24 | -0.32 | -1.42 to 0.77 |
| 60-64 vs 21-24 | 1.30 | 0.20 to 2.40 |
| 65-69 vs 21-24 | 2.10 | 0.96 to 3.25 |
| 70+ vs 21-24 | 3.00 | 1.71 to 4.28 |
| Country of birth | | |
| Non-UK-born vs UK-born | 0.08 | -0.28 to 0.45 |
| Unpaid care | | |
| Higher intensity: 20-49 hours vs Not a carer | 0.70 | 0.15 to 1.24 |
| Lower intensity: 1-19 hours vs Not a carer | -0.60 | -0.90 to -0.31 |
| Very high intensity: 50+ hours vs Not a carer | -0.28 | -0.88 to 0.33 |
| Dependent children | | |
| Has dependent children vs No dependent children | 1.21 | 0.99 to 1.42 |
| Disability | | |
| Limited vs Not disabled | -1.28 | -1.61 to -0.95 |
| Not limited vs Not disabled | -1.32 | -1.58 to -1.06 |
| Ethnic group | | |
| Asian vs White | 2.37 | 1.92 to 2.82 |
| Black vs White | -2.11 | -2.57 to -1.65 |
| Mixed vs White | -3.33 | -4.16 to -2.50 |
| Other vs White | -0.12 | -1.02 to 0.77 |
| Adult nursing | | |
| Registered vs not registered | 1.28 | 0.92 to 1.64 |
| Children's nursing | | |
| Registered vs not registered | 2.67 | 2.32 to 3.02 |
| Learning disability nursing | | |
| Registered vs not registered | -6.20 | -6.93 to -5.47 |
| Mental health nursing | | |
| Registered vs not registered | -4.79 | -5.26 to -4.33 |

| Contrast | Difference (pp) | 95% CI (pp) |
|---|---|---|
| General health | | |
| Bad/ very bad vs Very good/ good | -0.48 | -1.40 to 0.43 |
| Fair vs Very good/ good | 0.49 | 0.14 to 0.84 |
| Time since initial registration | | |
| 1-4 years vs <1 years | 0.02 | -0.29 to 0.33 |
| 10-19 years vs <1 years | -6.82 | -7.17 to -6.47 |
| 20-29 years vs <1 years | -14.28 | -14.74 to -13.81 |
| 30+ years vs <1 years | -18.71 | -19.29 to -18.13 |
| 5-9 years vs <1 years | -3.53 | -3.88 to -3.19 |
| Marital status | | |
| Divorced vs Never married | -1.21 | -1.53 to -0.90 |
| Married/ civil partnership vs Never married | -1.25 | -1.49 to -1.01 |
| Separated vs Never married | -0.50 | -1.01 to 0.00 |
| Widowed vs Never married | 0.22 | -0.43 to 0.87 |
| Country of residence | | |
| Wales vs England | 1.70 | 1.20 to 2.20 |
| Area of residence | | |
| Rural vs Urban | -1.26 | -1.49 to -1.03 |
| Sex | | |
| Male vs Female | -5.44 | -5.76 to -5.11 |
| Country of initial training | | |
| Inside EU/EEA vs England | -1.72 | -2.44 to -1.00 |
| N. Ireland vs England | -2.77 | -4.57 to -0.96 |
| Outside EU/EEA vs England | 3.92 | 3.54 to 4.31 |
| Scotland vs England | -2.30 | -3.13 to -1.46 |
| Wales vs England | 0.47 | -0.14 to 1.08 |

Note. Complete-case sample: 499,190. Effects are average differences in predicted probability, expressed in percentage points (pp). CI, confidence interval; UK, United Kingdom; EU, European Union; EEA, European Economic Area.

**Table S4:** Variable sources and analytical coding.

| Variable | Source | Analytical categories |
| --- | --- | --- |
| Main occupation | Census | SOC2020 2232-2237 vs all other valid codes (including 2231). |
| Age (years) | Census | 21-24 (Ref.); 25-29; 30-34; 35-39; 40-44; 45-49; 50-54; 55-59; 60-64; 65-69; 70+ |
| Sex | Census | Female (Ref.); Male |
| Ethnic group | Census | White (Ref.); Asian; Black; Mixed; Other |
| Country of birth | Census | UK-born (Ref.); Born outside UK |
| Marital status | Census | Never married (Ref.); Divorced; Married or civil partnership; Separated; Widowed |
| General health | Census | Very good/ good (Ref.); Fair; Bad or very bad |
| Disability | Census | Not disabled (Ref.); Activities not limited; Activities limited |
| Unpaid care | Census | Not a carer (Ref.); Lower intensity: 1-19 hours; Higher intensity: 20-49 hours; Very high intensity: 50+ hours |
| Dependent children | Census | No dependent children (Ref.); Has dependent children |
| Area of residence | Census | Urban (Ref.); Rural |
| Country of initial training | NMC register | England (Ref.); Inside EU/EEA (outside UK); Northern Ireland; Outside EU/EEA (outside UK); Scotland; Wales |
| Country of residence | Census | England (Ref.); Wales |
| Time since initial registration | NMC register | $<1$ years (Ref.); 1-4 years; 5-9 years; 10-19 years; 20-29 years; 30+ years |
| Adult nursing | NMC register | Not registered in field (Ref.); registered in field |
| Children's nursing | NMC register | Not registered in field (Ref.); registered in field |
| Mental health nursing | NMC register | Not registered in field (Ref.); registered in field |
| Learning disability nursing | NMC register | Not registered in field (Ref.); registered in field |
| Weekly working hours | Census | 0-15; 16-30; 31-48; $\geq 49$ hours. Descriptive only. |

Note. Ref., model reference category. NMC, Nursing and Midwifery Council; SOC2020, Standard Occupational Classification 2020; UK, United Kingdom; EU, European Union; EEA, European Economic Area. Nursing fields are separate binary indicators. Time since registration is not time employed.

**Table S5:** Source-reported variable availability and complete-case selection.

| Characteristic | Available n | Difference from 503,635 |
| --- | --- | --- |
| Age group (years) | 503,635 | 0 |
| Sex | 503,635 | 0 |
| Ethnic group | 503,635 | 0 |
| Country of birth | 503,635 | 0 |
| Marital status | 503,635 | 0 |
| General health | 503,635 | 0 |
| Disability | 503,635 | 0 |
| Unpaid care | 503,635 | 0 |
| Dependent children | 503,025 | 610 |
| Area of residence | 503,020 | 615 |
| Country of initial training | 499,840 | 3,795 |
| Time since initial registration | 503,635 | 0 |
| Adult nursing | 503,635 | 0 |
| Children's nursing | 503,635 | 0 |
| Mental health nursing | 503,635 | 0 |
| Learning disability nursing | 503,635 | 0 |
| Usual weekly working hours | 503,635 | 0 |
| Country of residence | 503,635 | 0 |
| Complete-case regression sample | 499,190 | 4,445 |

Note. Differences are arithmetic differences between independently rounded source counts. The cohort flow reports sequential exclusions for training (3,795), dependent children (610), area of residence (40) and time since registration ($<10$). Sequential exclusions are not marginal missingness.
